# Genetic fine-mapping of MHC in ankylosing spondylitis identifies an independent noncoding association

**DOI:** 10.64898/2026.12.21.26371085

**Authors:** Silja Tammi, Jarkko Toivonen, Jukka Partanen, FinnGen, Jarmo Ritari

## Abstract

Evidence of the MHC class I polypeptide–related sequence A (*MICA*) in the genetic predisposition to ankylosing spondylitis (AS) has remained inconsistent. We performed high-resolution fine-mapping of the major histocompatibility complex (MHC) in AS using SNPs and imputed classical and non-classical *HLA,* and *MICA/B* alleles in 3,838 cases from FinnGen and 1,258 cases from the UK Biobank (UKB). Conditioning on the established *HLA* class I risk alleles *HLA-B*27*, *HLA-B*40*, and *HLA* class II haplotypes showed that *MICA*007:01* allele remained an independent risk factor, and adding *MICA*007:01* to the conditional model revealed a remaining genome-wide significant association in the intergenic interval between *HLA-B* and *MICA* (rs200602998 in FinnGen and rs116666910 in UKB; *p*<5×10^−8^; odds ratio > 8), which map to long noncoding RNAs. Similar conditional analysis against plasma protein quantitative traits in UKB linked these lead variants to reduced circulating TIMP2, a protein previously implicated in AS pathobiology. These results identify a noncoding locus as an *HLA-B* and *MICA*-independent risk determinant and suggest common mechanism via regulation of TIMP2-related pathways.

## Introduction

AS is a chronic, debilitating rheumatic disease primarily affecting the vertebral column,^1^ with a strong genetic predisposition driven by the MHC locus on chromosome 6, particularly *HLA-B*27* which accounts for about 20% of the overall genetic risk.^2^ In addition to *HLA-B*27*, *HLA-B*40:01/02* and *HLA-DRB1*01:03* have also been reported to have an independent contribution to AS risk.^3^ Furthermore, the antigen-processing gene *ERAP1* on chromosome 5 confers a significant risk though epistasis in *HLA-B*27* positive individuals.^4^

Studies accounting for the effect of *HLA-B*27* have revealed residual association signals close to *HLA-B* but outside the coding region. A large multi-ancestry analysis by the IGAS Consortium reported association peaks near *HLA-B* after conditioning on *HLA-B*27.*^5^ Subsequent fine-mapping in European and Han Chinese cohorts refined the signal to specific *MICA* alleles, *MICA*007:01* and *MICA*019*, respectively, which were identified as risk alleles independent of *HLA-B*27*.^6^ The association of *MICA*019* was later replicated in a Taiwanese cohort, where it conferred risk among *HLA-B*27*–positive individuals.^7^ By contrast, a large European study failed to replicate the *MICA*007* association after controlling for *HLA-B*27*,^8^ underscoring the need for further fine-mapping efforts in independent European ancestry cohorts with functional follow-up analyses.

Accurate imputation of classical HLA (*HLA-A,* -*C*, -*B, -DQA, -DQB, -DRB, -DPB*) alleles and amino-acid polymorphisms using population-specific reference panels has enabled high-resolution fine-mapping of potentially causal risk variants within the MHC for complex human traits^9–11^ Until recently, comparable multi-population reference resources for non-classical HLA (*HLA-F*, -*G*, -*E*) and *MICA*/*B* loci were lacking,^12,13^ making it difficult to segregate localized association signal between genetically polymorphic, functionally differing non-synonymous and regulatory alleles.

To define the contribution of *MICA* in the genetic susceptibility to AS in European ancestry populations, we imputed alleles of non-classical *HLA* and *MICA/B* genes in FinnGen^14^ and UK Biobank^15^ using a multi-ancestry panel validated against clinical-grade reference data.^12^ Combined with classical *HLA* imputation, this approach enabled high-resolution MHC fine-mapping by integrating dense SNP genotypes with imputed allele calls. Our findings show that conditioning on classical *HLA* risk alleles and *MICA*007:01* allele leaves an independent signal in noncoding region between *HLA-B* and *MICA*, suggesting an independent MHC risk factor for AS.

## Results

### Conditional analyses

To assess the specific contribution of *MICA*, we first tested whether its association was independent of classical and other non-classical *HLA* (ncHLA) alleles by performing stepwise conditional analysis in the FinnGen (Table S1) discovery cohort of 3,838 cases and 352,103 controls.

Regression models included age, sex, batch, chip type, the first ten genetic principal components, and established class I risk alleles *HLA-B*27 and HLA-B*40*^3,16^ as covariates (Figure 1a, Table S2). Consistent with previous reports,^3^ independent SNP signals near *MICA* and in the class II region remained statistically significant (p < 5 x 10^-8^), and the lead SNP, rs200602998-delA (chr6:31386574), located between *HLA-B* and *MICA*, showed a strong effect (OR > 10). The class II SNP association signal was attributable to *HLA-DRB1*04:08* and *HLA-DQA1*03:03*, which remained significant in similarly conditioned classical and ncHLA allele-level analysis (Figure 1b). The allele analysis further confirmed that *MICA*007:01* was significantly associated with AS independently of *HLA-B*27 and HLA-B*40* while no other class I alleles reached significance (Figure 1b, Table S3).

**Figure 1.**
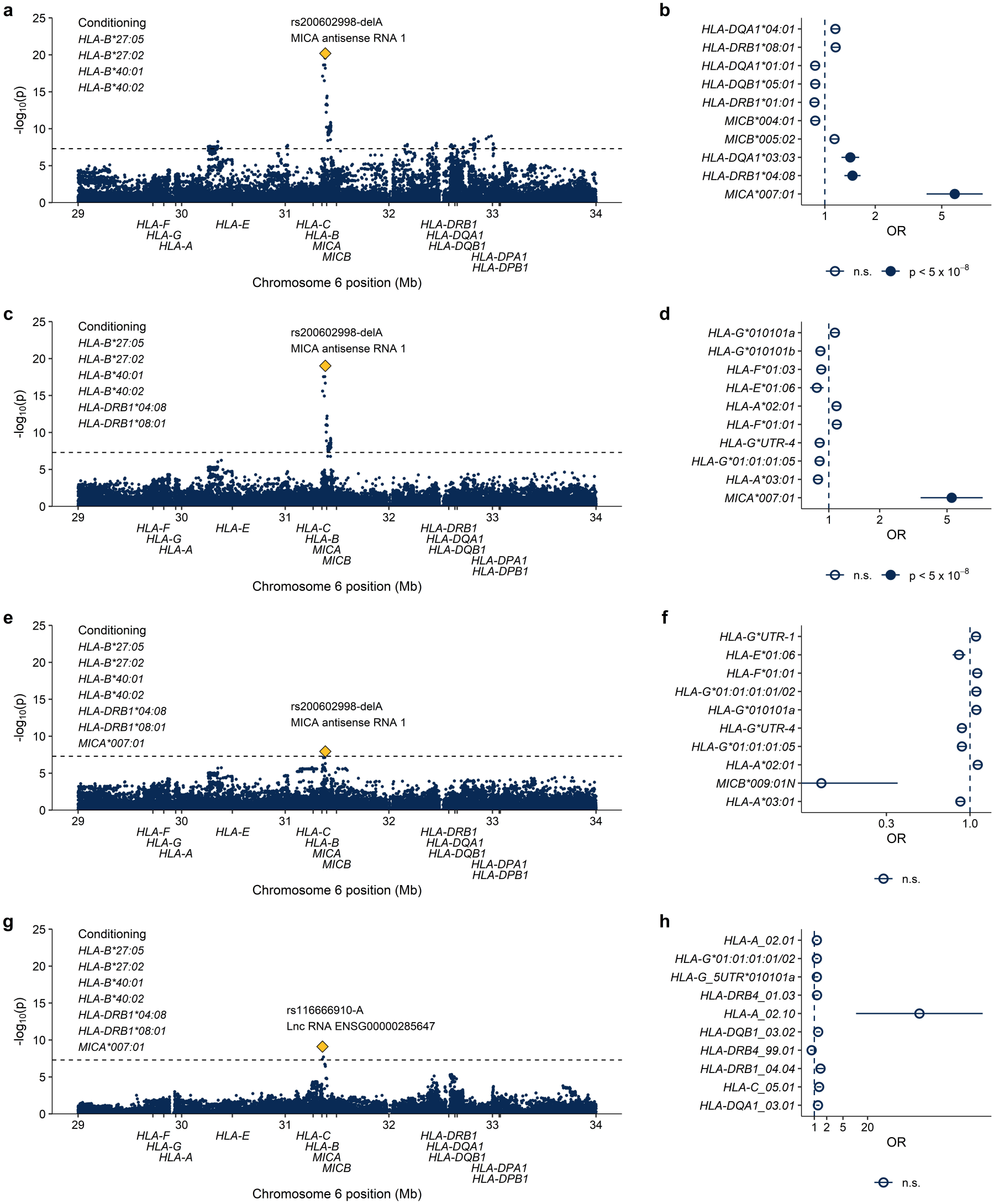
Manhattan plot of MHC fine-mapping in AS. a) Regional association plot of MHC SNPs in FinnGen after conditioning on the established class I risk alleles The highlighted lead risk variant is rs200602998-delA, located in the intergenic region between *HLA-B* and *MICA*. b) Associations of classical *HLA*, non-classical *HLA*, *MICA*, and *MICB* alleles under the conditioning model shown in (a). Each allele is analyzed separately adjusting for baseline covariates and conditioning alleles. c) Regional SNP associations after additional conditioning on *HLA-DRB1*04:08* and *HLA-DRB1*08:01* to account for the main residual class II signals. rs200602998-delA remains the lead association. d) Allele-level associations under the conditioning model shown in (c). Among the tested classical and non-classical *HLA* and *MICA/B* alleles, only *MICA*007:01* reaches genome-wide significance. e) Regional SNP associations after further conditioning on *MICA*007:01*. rs200602998-delA remains genome-wide significant, identifying a residual association that is statistically distinguishable from the included *HLA-B*, class II, and *MICA* effects. f) Allele-level associations under the conditioning model shown in (e). No tested classical or non-classical *HLA* or *MICA/B* allele remains genome-wide significant. g) Regional SNP associations in UK Biobank after applying the complete conditioning framework derived in FinnGen. The highlighted UK Biobank lead variant, rs116666910-A, is located in the same noncoding interval between *HLA-B* and *MICA* and is annotated to the long noncoding RNA ENSG00000285647. h) Allele-level associations in UK Biobank under the complete conditioning model. No tested classical or non-classical *HLA* or *MICA/B* allele reaches genome-wide significance. Regional plots show chromosome 6 position in Mb and −log_10_(p). The horizontal dashed line indicates the genome-wide significance threshold of p = 5 × 10^−8^. Forest plots show odds ratios with 95% confidence intervals; the vertical dashed line denotes an odds ratio of 1. Filled points denote genome-wide significant associations. FinnGen included 3,838 cases and 352,103 controls, and UK Biobank included 1,258 cases and 406,406 controls.

Conditioning additionally on the *HLA-DRB1*04:08* allele to further isolate the class II contribution abolished the class II SNP signal (Table S4), even though *HLA-DRB1*08:01*, *HLA-DQA1*04:01* and *HLA-DQB1*04:02* alleles remained significant (Table S5). These alleles form a tightly linked haplotype in the Finnish population (r^2^ > 0.985), prompting inclusion of *HLA-DRB1*08:01* as an additional covariate to adjust for the haplotype. This left a focused SNP signal close to *HLA-B* and *MICA,* with rs200602998-delA remaining the lead variant (Figure 1c, Table S6) and among the classical and ncHLA alleles only *MICA*007:01* retained significance (Figure 1d, Table S7). Consistently with earlier observations of Zhou and co-workers,^6^ these results indicated that AS risk is localized in the *MICA* region independently of *HLA-B*, class II alleles and other non-classical *HLA* and *MICA/B* alleles.

Adding *MICA*007:01* to the conditioning chain left the lead variant rs200602998-delA as the sole remaining significant signal while no classical or ncHLA alleles remained significant anymore (Figure 1e-f, Table S8-9). To test whether rs200602998-delA explained this remaining peak, we added it to the association models, which removed all MHC signals (Tables S10-S11), showing that *HLA-B*27:05, HLA-B*27:02, HLA-B*40:01, HLA-B*40:02, HLA-DRB1*04:08, HLA-DRB1*08:01, MICA*007:01*, and rs200602998-delA accounted for the original signal in FinnGen.

To verify the finding in an independent cohort, we analysed the UKB European ancestry cohort of 1,258 AS cases (ICD-10: M45) and 406,406 controls. We imputed ncHLA alleles using a multi-population model trained against clinical-grade reference.^12^ We next used the same conditional analysis as in FinnGen by including age, sex, the first ten genetic principal components, and *HLA-B*27:05, HLA-B*27:02, HLA-B*40:01, HLA-B*40:02, HLA-DRB1*04:08, HLA-DRB1*08:01* and *MICA*007:01* as model covariates. The results of the conditioned MHC SNP association analysis showed that the region identified by the FinnGen discovery analysis remained as the sole statistically significant region within the MHC (Figure 1g Table S12) with rs116666910-A (chr6:31359257) as the lead risk variant (p = 7.82 x 10^-10^; OR: 8.77; 95% CI: 4.39 - 17.52). The original FinnGen lead risk variant rs200602998-delA reached a similar effect size despite not being genome-wide significant (p = 3.6 x 10^-7^; OR: 9.541; 95% CI: 4.00 - 22.75) in the UKB analysis (Table S12). Consistent with the FinnGen analysis, no classical or ncHLA alleles remained significant after this conditioning in UKB (Figure 1h, Table S13).

### Sensitivity analyses

We performed sensitivity analyses to evaluate the effects of imputation uncertainty, and the potential instability of joint effect estimates in regression models. While the classical *HLA* allele dosages in our analyses included imputation posterior probability information, this was not the case for *MICA* alleles for which we initially used best-guess integer allele calls. To assess sensitivity to allele-dosage thresholding and imputation uncertainty of *MICA*, we re-ran the final conditional allele association model, that included conditioning on *MICA*007:01,* using the original *MICA*007:01* imputation posterior probabilities. This produced a comparable effect estimate and p-value for the lead variant rs200602998-delA in FinnGen (p = 5.52 × 10⁻¹⁵; OR = 13.74; 95% CI: 7.12–26.49), supporting the initial discovery finding.

Because of the high linkage disequilibrium between *HLA-B* and *MICA*, the main genetic variables in the conditional regression models are collinear. Consequently, only a small number of ankylosing spondylitis cases occurred independently of both *HLA-B*27* and *MICA*007:01*: five in FinnGen and five in UK Biobank. Under these conditions of collinearity, case-control imbalance, and low case counts, regression model effect estimates can become unstable. We therefore computed bootstrapped confidence intervals to assess the robustness of the joint effect estimates for the multivariable regression model including the observed lead SNP (rs200602998-delA in FinnGen, rs116666910-A in UKB) together with conditioning alleles (*HLA-B*27:05, HLA-B*27:02, HLA-B*40:01, HLA-B*40:02, HLA-DRB1*04:08, HLA-DRB1*08:01, MICA*007:01*) and basic covariates. This is the same model as in the final conditioning step shown in Figure 1e-f. The bootstrapped estimate and confidence intervals (approximate OR = 11; 95% CI: 5 – 22, Supplementary Figure 1) for the FinnGen lead variant rs200602998-delA did not differ substantially from those obtained from the parametric model in FinnGen (OR = 10.81; 95% CI: 8.61–22.44) (Table S8) or in UKB (OR = 9.54; 95% CI: 4.00-22.75) Table S12. Similarly, permutating the AS case-control labels showed that the mean of OR null distribution remained at approximately 1 (Supplementary Figure 1).

### Multivariable allele models

The region between *HLA-B* and *MICA* that remained significant after final conditioning on *MICA*007:01* allele harbored to some extent different SNP content and LD pattern between FinnGen and UKB (Figure 2a-b). In the multivariable allele model that contained all the genetic variables we conditioned on showed that in FinnGen data the UKB lead variant was not significant even though the effect size was relatively similar (Figure 2c-d). Despite no SNPs reaching significance in *HLA-DRB1, HLA-DRB1*08:01* allele was significant in FinnGen, but not in UKB (Figure 2c-f). Similarly, the FinnGen lead variant was not significant in UKB despite similar effect sizes (Figure 2e-f). This showed that even though the analysis pinpointed the 31.35 – 31.40 Mb region on chromosome 6 as an *HLA-B* and *MICA* independent region, it could not be unambiguously defined to a single variant.

**Figure 2.**
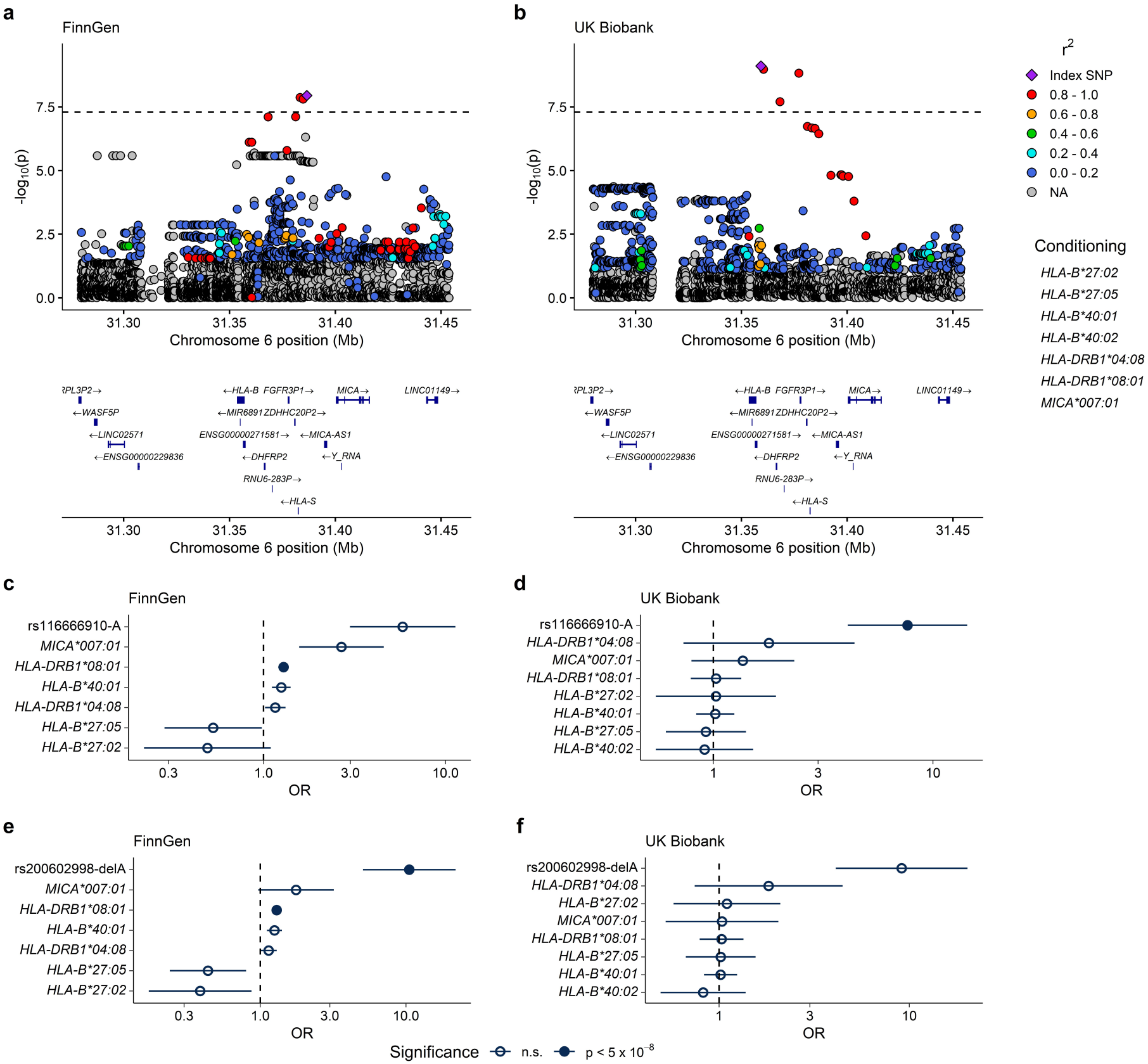
Comparison of the residual *HLA-B* – *MICA* intergenic association in FinnGen and UK Biobank. a-b) Regional association plots for the approximately 31.28 to 31.46 Mb interval on chromosome 6 in FinnGen (a) and UK Biobank (b) after full conditioning. Variants are coloured according to LD, expressed as r^2^, with the cohort-specific index variant. Purple diamonds identify the index variants, rs200602998-delA in FinnGen and rs116666910-A in UK Biobank. Grey points indicate variants for which linkage disequilibrium information was unavailable. The horizontal dashed line indicates the genome-wide significance threshold of p = 5 x 10^-8^. Gene and noncoding-transcript annotations within the interval are shown below each regional plot. c-d) Multivariable association models containing the UK Biobank lead variant rs116666910-A together with the conditioning alleles in FinnGen (c) and UK Biobank (d). e-f) Multivariable association models containing the FinnGen lead variant rs200602998-delA together with the conditioning alleles in FinnGen (e) and UK Biobank (f). Points show odds ratios and error bars show 95% confidence intervals on a logarithmic scale. Filled points denote genome-wide significant associations; vertical dashed lines indicate an odds ratio of 1. The cohort-specific lead variant shows a large effect in the corresponding cohort, while the alternative lead variant has a directionally consistent effect but does not reach genome-wide significance. These results localize the residual association to the same noncoding interval in both cohorts but do not resolve the signal to a single shared causal variant.

### Fine-mapped pQTL

To test whether the different lead alleles from FinnGen and UKB shared fine-mapped plasma protein quantitative traits, we conditioned pQTL regression models with *HLA-B*27:05, HLA-B*27:02, HLA-B*40:01, HLA-B*40:02, HLA-DRB1*04:08, HLA-DRB1*08:01*, and *MICA*007:01* for mapping the effect of the lead SNPs rs200602998-delA and rs116666910-A to 2,923 Olink plasma proteins in 45,000 UKB participants. Pearson’s correlation of pQTL effect sizes across all the proteins between the analyses for the two lead SNPs was 0.80. After Bonferroni correction over all the analyzed proteins, two proteins were significantly downregulated by the UKB lead SNP rs116666910-A: TIMP2 and TEK (Figure 3a, Supplementary Table 18). The FinnGen lead SNP rs200602998-delA significantly downregulated TIMP2 (Figure 3b, Supplementary Table 19).

**Figure 3.**
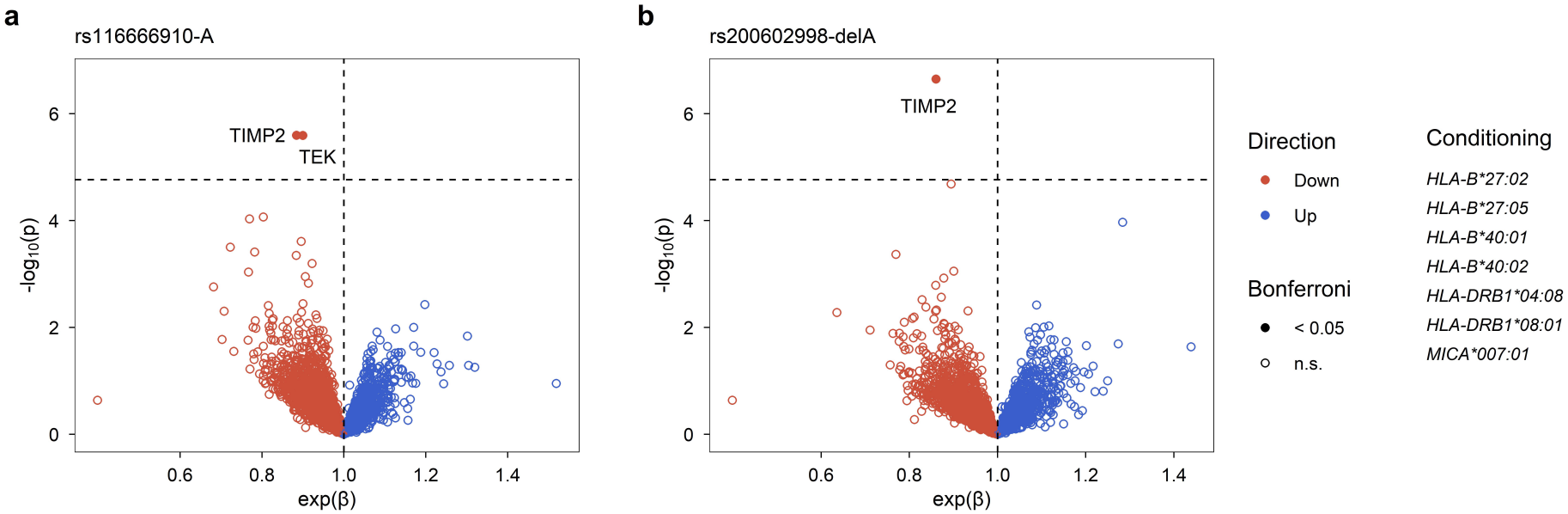
Plasma protein associations of the AS lead variants after conditioning on *HLA* and *MICA* risk alleles. Volcano plots show associations of the UK Biobank and FinnGen lead variants with 2,923 Olink plasma protein assays in UK Biobank participants. Protein-level regression models were adjusted for the full allele chain as well as age, sex, and the first ten genetic principal components. a) Associations between rs116666910-A, the UK Biobank lead allele, and plasma protein levels. rs116666910-A is significantly associated with lower TIMP2 and TEK levels after Bonferroni correction. b) Associations between rs200602998-delA, the FinnGen lead allele, and plasma protein levels. rs200602998-delA is significantly associated with lower TIMP2 levels after Bonferroni correction. The x-axis shows the protein association effect expressed as a transformed linear regression coefficient (beta), with values below 1 indicating lower and values above 1 indicating higher protein levels per copy of the effect allele. The vertical dashed line denotes the null value of 1. Red and blue points indicate lower and higher protein levels, respectively. Filled points pass the Bonferroni-corrected significance threshold shown by the horizontal dashed line; open points are non-significant after correction. The correlation between protein-association effect estimates for the two variants across all assays was 0.80.

### Imputation quality

Imputation quality was generally high across the analyzed variants. In FinnGen, the *MICA* locus had a mean allele posterior probability (PP) of 0.990 (SD = 0.0365) in AS cases and 0.985 (SD = 0.0770) in controls. For *MICA*007:01*, the corresponding values were 0.992 (SD = 0.0332) and 0.985 (SD = 0.0541), respectively. The SNPs rs200602998-delA and rs116666910-A showed near-perfect imputation quality, with mean INFO scores of 1.00 and batch-specific values ranging from 0.99 to 1.00. The *HLA-B*27* and *HLA-B*40* alleles had an INFO score of 0.88, except for *HLA-B*27:02*, which had an INFO score of 0.51.

## Methods

### Study cohorts and endpoint phenotype

The FinnGen research project^14^ is a public-private partnership in genomics and personalized medicine (www.finngen.fi/en) involving Finnish universities, biobanks, hospital districts and international pharmaceutical companies. FinnGen data freeze 12 (R12) consists of 520,210 biobank donors with genetic and electronic health record data, including participants with acute and chronic diseases, healthy volunteers, and population collections. FinnGen summary statistics data are available at https://r12.finngen.fi/. Contributing institutional FinnGen members are listed in Table S1. The AS endpoint definition was based on the International Classification of Diseases, 10th Revision (ICD-10) code M45. A detailed endpoint description is available at https://r12.risteys.finngen.fi/endpoints/M13_ANKYLOSPON.

The UK Biobank (UKB)^15^ is a large prospective cohort comprising genotypic and phenotypic data from more than 500,000 volunteer participants who were aged 37 to 73 years at recruitment.

Comprehensive summary statistics from the UKB are publicly available through the Pan-UK Biobank resource (https://pan.ukbb.broadinstitute.org/). The AS endpoint in the UKB was defined using ICD-10 diagnosis data extracted from data-fields 41202 and 41270. Individuals with ICD-10 code M45 were classified as cases, whereas participants without an M45 diagnosis were classified as controls. Analyses were restricted to individuals of European genetic ancestry using UKB data field 22006, and participants who had withdrawn consent were excluded prior to analysis.

### Ethics

Study subjects in FinnGen provided informed consent for biobank research, based on the Finnish Biobank Act. Alternatively, separate research cohorts, collected prior the Finnish Biobank Act came into effect (in September 2013) and start of FinnGen (August 2017), were collected based on study-specific consents and later transferred to the Finnish biobanks after approval by Fimea (Finnish Medicines Agency), the National Supervisory Authority for Welfare and Health. Recruitment protocols followed the biobank protocols approved by Fimea. The Coordinating Ethics Committee of the Hospital District of Helsinki and Uusimaa (HUS) statement number for the FinnGen study is Nr HUS/990/2017. FinnGen approval codes are available in Supplementary Information.

All UKB participants have provided informed consent. In the present study, we analyzed phenotype and major histocompatibility complex (MHC) genetic data from UKB participants under the approved UK Biobank application license number 74245.

### Genetic data

FinnGen microarray-based genotyping data were called and filtered for variant and sample quality, followed by phasing and imputation as described previously^14^ and in online documentation at https://finngen.gitbook.io/documentation. MHC SNP genotypes in hg38 build were extracted from data release R12 PLINK-formatted genotype files.

For ncHLA and *MICA/B* imputation, UKB MHC SNP genotype data in hg19 build were extracted from UKB genotype file ukb22828_c6_b0_v3.bgen and its associated sample file ukb22828_c1_b0_v3_s487219.sample using PLINK2 commands --chr 6 --from-mb 29.5 --to-mb 33.5. The genotypes in the region 29 – 32 Mbp on chromosome 6 were converted to VCF format with PLINK version v.2.019 (PLINK2, version 2.00a3.7LM) using parameters --export vcf vcf-dosage=DS bgz. The VCF file was lifted over from assembly GRCh37 to GRCh38 using Picard (LiftoverVcf) (http://broadinstitute.github.io/picard) version 2.22.0 (RRID:SCR_006525) with chain file b37ToHg38.over.chain.gz (https://raw.githubusercontent.com/broadinstitute/gatk/master/scripts/funcotator/data_sources/gnomAD/b37ToHg38.over.chain) and human hg38 reference genome file (https://github.com/broadinstitute/gatk/blob/master/src/test/resources/large/Homo_sapiens_assembly38.fasta.gz). In other genetic analysis we used the UKB topMED genetic data in hg38 build.

### Imputation of classical and non-classical HLA and MICA/B alleles

FinnGen classical HLA alleles were imputed using a population-specific reference panel^17^ as a part of the FinnGen processing pipeline (https://finngen.gitbook.io/documentation). In the UKB, classical HLA data were obtained from UKB data field 22182. HLA gene and allele annotations for the imputed data were retrieved from https://biobank.ctsu.ox.ac.uk/ukb/ukb/auxdata/ukb_hla_v2.txt. A multi-population reference panel^12^

(https://github.com/FRCBS/HLA_EFG_MICAB_imputation/tree/main/models/1000G_FIN) comprising Finnish blood donors and 1000 Genomes samples was used to impute alleles of *HLA-E, -F, MICA*, and *MICB* at two-field resolution, and the alleles and haplotypes of *HLA-G* at four-field resolution, from SNP genotype data using hlaPredict function from HIBAG^18^ v1.5 in FinnGen and v1.38.2 in the UKB. SNP genotypes in hg38 build within the MHC region on chromosome 6 required by the imputation models were extracted from plink-formatted genotype files using PLINK2 v.2.019 command ‘extract’. Imputation model VI from the GitHub repository was used for all other genes except *HLA-G, HLA-G* 3’ UTR, and *HLA-G* 5’ UTR, for which model I was used. Imputed classical HLA, ncHLA/MIC allele data were converted to PLINK genotype format for association analysis by first converting the imputation output into PLINK text format (.ped/.map) using a custom R script, followed by conversion to binary PLINK format with the PLINK2 ‘make-pgen’ command.

For ncHLA and *MICA/B* alleles, imputation quality was assessed from posterior probability output tables of HIBAG while for other variants the impute INFO score from FinnGen pipeline was used.

### Conditional analyses

Associations of MHC-region SNPs and imputed classical and non-classical HLA (ncHLA) alleles, including *MICA* and *MICB*, with AS were evaluated using stepwise conditional analyses under an additive genetic model. All analyses were adjusted for baseline covariates in both FinnGen and UKB (see Model covariates chapter). SNP association testing was performed using Regenie^19^ v3.6, whereas associations of classical HLA and ncHLA alleles were analysed using Bayesian logistic regression implemented in the bayesglm function from the R package arm^20^ v1.14-4.

In the initial conditional model, four previously established HLA class I risk alleles for AS, *HLA-B*27:05*, *HLA-B*27:02*, *HLA-B*40:01*, and *HLA-B*40:02,*^3^ were included as additional covariates. Conditional association analyses were then performed for all MHC-region SNPs, classical HLA and ncHLA alleles including *MICA/B*.

After conditioning on the known class I risk alleles, remaining genome-wide significant signals (p < 5 × 10⁻⁸) were observed within the HLA class I and class II regions. To remove the class II effects from the class I association signal, the lead HLA alleles *HLA-DRB1*04:08* and *HLA-DQA1*03:03* were selected. Because these alleles were in strong linkage disequilibrium, *HLA-DRB1*04:08*, which showed the stronger association signal, was selected as a proxy for the underlying haplotype and added as an additional covariate in the subsequent conditional model.

Conditioning on *HLA-DRB1*04:08* identified *HLA-DRB1*08:01* as an independent class II association signal. Inclusion of *HLA-DRB1*08:01* in the model attenuated the class II association peak while the class I SNP association signal located between *HLA-B* and *MICA* remained statistically significant. At the allele-level, this signal corresponded to *MICA*007:01*, which remained significantly associated in the ncHLA allele analysis. In the next step, following the inclusion of *MICA*007:01* as a covariate, a genome-wide significant association peak remained, represented by the lead SNP rs200602998-delA. At this stage, no classical or ncHLA alleles, including *MICA/B*, remained significantly associated with AS.

In summary, the final conditional model in FinnGen included *HLA-B*27:05, HLA-B*27:02, HLA-B*40:01, HLA-B*40:02, HLA-DRB1*04:08, HLA-DRB1*08:01,* and *MICA*007:01* as covariates, identifying rs200602998-delA (chr6:31,386,574) as the lead residual association signal.

To independently replicate these findings, the complete conditioning framework derived from FinnGen (*HLA-B*27:05, HLA-B*27:02, HLA-B*40:01, HLA-B*40:02, HLA-DRB1*04:08, HLA-DRB1*08:01,* and *MICA*007:01*) was applied in the UK Biobank cohort. SNP associations were analysed using PLINK2, whereas classical and ncHLA allele associations were analysed using bayesglm, employing the same basic covariates as in FinnGen (see Model covariates chapter).

### Resampling

Permutation and bootstrap analyses were performed on bayesglm conditional regression model that included *HLA-B*27:05, HLA-B*27:02, HLA-B*40:01, HLA-B*40:02, HLA-DRB1*04:08, HLA-DRB1*08:01,* and *MICA*007:01,* as well as the identified lead SNP (rs200602998-delA in FinnGen, rs116666910-A in UKB) in FinnGen and UKB data separately. For the permutation analysis, we performed 1000 random shuffling of the AS case-control label while retaining the original genotype and covariate structure, and the conditional Bayesian logistic regression model was re-fitted for each iteration. Regression estimate, z-value and p-value from each iteration were recorded. The bootstrapping was done similarly, taking 1000 random samples with replacement from the input data. The bootstrap distributions were used to estimate coefficient stability and 95% percentile confidence intervals. The resulting distributions were visualized using histograms.

### Plasma protein quantitative trait analysis

Olink plasma protein data in the UKB were available from the UKB Pharma Proteomics Project consortium (https://biobank.ctsu.ox.ac.uk/crystal/ukb/docs/Olink_proteomics_data.pdf) consisting of measurements of 2,923 proteins in 55,000 individuals. Each assay was treated as a separate quantitative phenotype, and participants with missing phenotype or covariate data were excluded on a protein-specific basis. Associations between lead SNPs rs200602998-delA and rs116666910-A and Olink protein levels were tested using additive linear regression with bayesglm function from R library arm v1.14-4. Models were adjusted for age, sex, the first ten genetic principal components and *HLA-B*27*05, HLA-B*27*02, HLA-B*40*01, HLA-B*40*02, HLA-DRB1*04:08, HLA-DRB1*08:01,* and *MICA*007:01* alleles to replicate the full conditional analysis used for fine-mapping MHC SNPs and classical and ncHLA alleles. For each SNP genotype–protein pair, the effect estimate, standard error, 95% confidence interval, and p-value were extracted. Protein-specific results were combined in R v4.4 or higher, and multiple testing was controlled using Bonferroni correction over all the analyzed proteins. Effect estimates are expressed as the mean difference in original measured units per additional copy of the effect allele.

### Model covariates

The basic covariates used in all models in FinnGen were age at death or end of follow-up, sex, region of birth, FinnGen2 chip, batch, and the first ten genetic principal components. In UKB, the basic covariates were age at recruitment (data-field 21022), sex (data-field 22001), and the first ten genetic principal components (data-field 22009).

### Plotting

R package ggplot2 v4.0.1^21^ was used to create the plots. For the Locuszoom plots, the R package locuszoomr^22^ v0.3.8 was used together with the annotation package EnsDb.Hsapiens.v86^23^ v2.99.0.

## Discussion

We performed high-resolution fine-mapping of the MHC in AS to assess whether the association at *MICA* is independent of established *HLA* risk alleles. Our results demonstrated three principal findings. First, *MICA*007:01* remained associated with AS after adjustment for the established *HLA-B* risk alleles and residual class II haplotypes. Second, additional conditioning on *MICA*007:01* did not remove a genome-wide significant association in the intergenic region between *HLA-B* and *MICA*. This signal was observed in both FinnGen and UK Biobank, although the lead variants differed likely because of cohort-specific LD patterns. Third, conditional plasma pQTL analyses linked both lead variants to lower circulating TIMP2, providing a potential functional connection between the genetically implicated region and extracellular matrix remodeling in AS.

Our findings help reconcile previously inconsistent evidence concerning *MICA* in AS. Zhou and colleagues reported *HLA-B*27*-independent associations of *MICA* alleles in European and Han Chinese cohorts, whereas a subsequent large European study did not detect an independent *MICA*007* association after adjustment for *HLA-B*27.*^6,8^ Associations involving *MICA*019* in Taiwanese individuals and *MICA*-region variants in a Swedish cohort provide additional evidence that this locus may contribute to susceptibility, although the associated alleles and variants seem to differ among populations.^7,24^ Our results support an independent contribution of *MICA*007:01* in two European-ancestry cohorts. Importantly, however, they also indicate that *MICA* is not independent of intergenic SNPs, and the regional association cannot be reduced to a single variant. The persistence of an intergenic signal after conditioning on *MICA*007:01* suggests that earlier studies may have captured partly overlapping effects of classical *HLA* alleles, *MICA* alleles, and regulatory variants carried on MHC haplotypes.

We chose the order of conditioning to address a specific question rather than to construct a purely data-driven forward-selection model. We first adjusted for established class I risk alleles, followed by the residual class II signals, and then tested whether *MICA*007:01* and the intergenic variants still retained evidence of association. This design allowed us to evaluate whether the class I region contained effects distinguishable from the recognized *HLA-B* and class II contributions. Our approach, however, does not establish that the selected covariates constitute the only possible representation of the underlying HLA haplotypes, nor does it determine the causal ordering of the associated variants. Nevertheless, the disappearance of the remaining MHC association after inclusion of the lead SNP supports the internal consistency of the conditional model and indicates that the major detectable signals in FinnGen were accounted for by the selected classical HLA alleles, *MICA*007:01*, and the intergenic locus.

A key observation is that the intergenic variants did not arise solely because of conditioning on correlated *HLA* and *MICA* alleles. The corresponding variants were already among the strongly associated SNPs before any HLA conditioning ( https://r13.finngen.fi/variant/6:31386574-TA-T, https://pheweb.org/UKB-SAIGE/variant/6-31327034-C-A), while adjustment progressively separated their contribution from the surrounding association peak. This argues against an explanation based exclusively on a conditioning-induced sign reversal or other numerical artefact. Furthermore, the residual association was reproduced in UKB using the conditioning framework derived in FinnGen, and similar effect estimates were obtained for the lead variants across cohorts. Model instability is also unlikely to explain this association, as resampling analyses of the full conditional model produced estimates consistent with those of the parametric model. They do not, however, eliminate all uncertainty resulting from the high LD, sparse genotype combinations, and limited number of cases carrying the risk variants independently of *HLA-B*27* and *MICA*007:01*. The large odds ratios should consequently be interpreted cautiously, particularly with respect to their exact magnitude.

### The FinnGen and UKB analyses converged on the same approximately

31.35 to 31.40 Mb interval but did not identify an unambiguous shared variant. Each lead variant showed a directionally consistent and similarly large effect in the other cohort but did not remain equally significant likely because of differences not measured and controlled by the experimental design. This pattern is compatible with both variants tagging the same underlying functional haplotype, although distinct population-enriched causal variants cannot be excluded. The Finnish population history may facilitate localization of some MHC signals through distinctive haplotype structure,^25^ but it may also produce associations with variants that are rare or poorly tagged elsewhere. Statistical fine-mapping across larger and more ancestrally diverse cohorts, together with sequence-based genotyping of the interval, will be necessary to distinguish the causal variant from correlated markers.

The same intergenic region has also been implicated in Behçet’s disease independently of the principal *HLA-B*51* risk allele in Turkish and Italian populations.^26^ The reported lead variant, rs116799036, lies only a few kilobases from the lead variants identified in our analysis. Although physical proximity does not establish a shared causal mechanism, these findings provide independent evidence that the *HLA-B–MICA* interval may contain functionally relevant regulatory variation in rheumatic diseases.

The associated interval is noncoding and overlaps long noncoding RNA annotations, suggesting that its effect may involve regulation rather than an altered *HLA* or *MICA* protein sequence. Several mechanisms are plausible, including effects on local transcription, enhancer activity, chromatin accessibility, or allele-specific regulation of genes within the class I region.^27,28^ Long-range regulatory effects are also possible in the densely regulated MHC. The present association data cannot directly identify the relevant cell type, target gene, or molecular mechanism.

Functional evaluation should therefore include haplotype inference, expression and splicing QTL analyses in relevant cell populations, as well as allele-specific expression and perturbation experiments of candidate regulatory elements. Because AS pathology involves both immune activation and tissue remodeling at entheses and joints,^29^ studies in activated immune cells and stromal cells may be particularly informative.

Our conditional pQTL analysis provided an additional line of evidence by associating both lead variants with reduced circulating TIMP2. TIMP2 is an endogenous regulator of matrix metalloproteinase activity and thereby contributes to extracellular-matrix turnover, composition, and tissue homeostasis.^30^ This is biologically relevant because dysregulated metalloproteinase activity has been associated with inflammation, disease activity, and joint pathology in spondyloarthritis, and previous studies have reported altered circulating or synovial levels of matrix metalloproteinases (MMPs) and their inhibitors.^31,32^ Nevertheless, circulating protein associations cannot by themselves demonstrate that TIMP2 mediates genetic susceptibility to AS since the effects in blood plasma can differ from those of the primary disease site. Replication using independent proteomic platforms and measurements in AS-related tissues would strengthen the functional interpretation.

Overall, our study has several strengths. The analyses combined dense SNP data with imputed classical *HLA* and non-classical *HLA/MICA/B* alleles and applied a predefined conditional framework in an independent UKB cohort. Replication of the regional association in UKB reduces the likelihood that the finding is specific to Finnish population structure or to a single analytical pipeline. Sensitivity analyses using *MICA* posterior probabilities addressed uncertainty introduced by best-guess allele calls, while bootstrap and permutation analyses evaluated the stability of the highly conditioned regression models. Finally, the proteomic analysis assessed plasma proteins using the same *HLA* and *MICA* conditioning framework, enabling functional prioritization that was aligned with the genetic analysis.

Several limitations should also be considered. First, strong LD across the MHC prevents definitive separation of correlated alleles and regulatory variants through conditional regression alone. Second, some genotype combinations were represented by very few AS cases, increasing uncertainty in joint effect estimates despite Bayesian regularization and resampling. Third, the FinnGen and UK Biobank phenotypes were based primarily on ICD-10 code M45 and may differ in diagnostic practices, disease severity, and ascertainment. Misclassification would generally be expected to reduce power, but cohort-specific phenotype composition could affect estimates for rare variants. Fourth, the analyses were largely restricted to European ancestry participants. The frequencies and linkage patterns of the implicated variants may differ substantially in East Asian and African populations, where other *HLA* and *MICA* associations have been reported. Finally, even though pQTL associations provide indirect functional evidence, they were measured in blood plasma in a subset of UKB participants rather than in disease-relevant tissues of AS patients.

In conclusion, our results support a noncoding risk interval between *HLA-B* and *MICA* that remains significant after adjustment for established class I alleles, major class II haplotypes, and *MICA*007:01*. The previous fine-mapping of the same interval in Behçet’s disease and the shared association of the cohort-specific lead variants with reduced circulating TIMP2 supports the biological relevance of this interval. The findings refine the genetic architecture of AS within the MHC and identify a regulatory region for further functional investigation, but additional long-read sequencing and experimental evidence will be required to establish the causal variant, target gene, and molecular mechanism.

## Data availability

All analysis summary statistics are available as Supplementary Tables.

Individual-level participant data from FinnGen and UK Biobank cannot be made publicly available by the authors due to data protection restrictions.

For FinnGen, access to individual-level sensitive health data is governed by Finnish and European legislation, including the General Data Protection Regulation (GDPR). Researchers may apply for access to Finnish health registry data through Findata (https://findata.fi/en/permits/) and for individual-level genotype data through the Fingenious portal (https://site.fingenious.fi/en/), maintained by the Finnish Biobank Cooperative (FINBB) (https://finbb.fi/en/), subject to the relevant regulatory approvals.

For UK Biobank, the data were obtained under an approved research application and are available to qualified researchers through UK Biobank’s established access procedures. Researchers may apply directly to UK Biobank for access to the data via the UK Biobank Access Management System (https://www.ukbiobank.ac.uk/enable-your-research/apply-for-access), subject to review and approval.

## Code availability

Analysis code is available in GitHub at https://github.com/FRCBS/AS_MHC_finemap.

## Acknowledgements

We want to acknowledge the participants and investigators of the FinnGen study. The FinnGen project is funded by two grants from Business Finland (HUS 4685/31/2016 and UH 4386/31/2016) and the following industry partners: AbbVie Inc., Alnylam Pharmaceuticals, Inc., AstraZeneca UK Ltd, Bayer AG, Biogen MA Inc., Boehringer Ingelheim International GmbH, Bristol Myers Squibb Inc. (and Celgene Corporation & Celgene International II Sàrl), Genentech Inc., GlaxoSmithKline Intellectual Property Development Ltd., Johnson&Johnson Innovative Medicine Inc., Maze Therapeutics Inc., Merck Sharp & Dohme LCC, Novartis AG, Pfizer Inc. and Sanofi US Services Inc. Following biobanks are acknowledged for delivering biobank samples to FinnGen: Auria Biobank (https://www.auria.fi/biopankki/en/), THL Biobank (https://thl.fi/en/our-services/thl-biobank1), Helsinki Biobank (https://www.helsinginbiopankki.fi/en/front-page), Biobank Borealis of Northern Finland (https://oys.fi/en/front-page/for-researchers/biobank-borealis-of-northern-finland/), Finnish Clinical Biobank Tampere (https://www.pirha.fi/web/english/for-professionals/finnish-clinical-biobank-tampere), Biobank of Eastern Finland (https://www.ita-suomenbiopankki.fi/?lang=en), Central Finland Biobank (https://www.hyvaks.fi/sairaala-nova/biopankki), Finnish Red Cross Blood Service Biobank (https://www.veripalvelu.fi/en/biobank/). Terveystalo Biobank and Arctic Biobank (https://www.oulu.fi/en/university/faculties-and-units/faculty-medicine/northern-finland-birth-cohorts-and-arctic-biobank). All Finnish Biobanks are members of BBMRI.fi infrastructure (https://www.bbmri-eric.eu/national-nodes/finland/). Finnish Biobank Cooperative -FINBB (https://finbb.fi/) is the coordinator of BBMRI-ERIC operations in Finland. The Finnish biobank data can be accessed through the Fingenious ® services (https://site.fingenious.fi/en/) managed by FINBB.

We acknowledge the use of AI (Microsoft Copilot) for English language editing. AI was not used for study design, data analysis, interpretation of results, or generation of scientific conclusions. All outputs were critically reviewed by the authors, who take full responsibility for the final content.

This study was supported by a research grant from the Finnish Government VTR funding to the Finnish Red Cross Blood Service. JR is supported by the Sigrid Jusélius Foundation.

## Notes

### Competing Interest Statement

The authors have declared no competing interest.

### Author Declarations

Study subjects in FinnGen provided informed consent for biobank research, based on the Finnish Biobank Act. Alternatively, separate research cohorts, collected prior the Finnish Biobank Act came into effect (in September 2013) and start of FinnGen (August 2017), were collected based on study-specific consents and later transferred to the Finnish biobanks after approval by Fimea (Finnish Medicines Agency), the National Supervisory Authority for Welfare and Health. Recruitment protocols followed the biobank protocols approved by Fimea. Coordinating Ethics Committee of the Hospital District of Helsinki and Uusimaa (HUS) statement number for the FinnGen study is Nr HUS/990/2017. All UKB participants have provided informed consent. In the present study, we analyzed phenotype and major histocompatibility complex (MHC) genetic data from UKB participants under the approved UK Biobank application license number 74245.

